# Blood urea nitrogen and incident disability in older adults with diabetes: evidence from CHARLS with a cross-sectional consistency check in NHANES

**DOI:** 10.64898/2026.12.05.26369734

**Authors:** Xiaoyu Liang, Liang Zhou, Shanlin Hu

## Abstract

**Background:** Blood urea nitrogen (BUN) is printed on routine metabolic panels and linked to frailty and disability observationally, but whether it survives demographic adjustment or is uniform across populations is unknown.

**Methods:** We followed 12,688 CHARLS participants aged >=45 with baseline BUN for any activities-of-daily-living (ADL) difficulty across four waves, using mixed-effects logistic and Cox models, an adjustment ladder, cystatin C, and interaction tests; the interaction structure was then audited in NHANES 2007-2018 (age >=60, N=8,891, survey-weighted) for directional consistency and boundary mapping, with pre-specified post hoc outcome-narrowing tests.

**Results:** In the CHARLS general population, age alone absorbed >95% of the crude association (odds ratio [OR] 1.14 per SD to 1.02), cystatin C drove it to unity (OR 1.006), and the incidence caliber was null even crude. Diabetes was the only modifier surviving 66-test correction (p=0.00031). Within CHARLS diabetes (n=1,643), higher BUN predicted incident ADL difficulty (hazard ratio 1.17 per SD; >20 mg/dL: 1.46), independent of cystatin C (incidence caliber). In NHANES, the association was directionally consistent in diabetes (OR 1.19) but also positive without diabetes (OR 1.26); no effect modification was detected (p=0.50), and outcome-narrowing tests did not support the construct-width explanation (all q>=0.38). Mendelian randomization was uninformative for diabetes-restricted effects (<0.2% power).

**Conclusions:** In CHARLS, the crude general-population BUN-disability association is an age-confounding artifact. Within diabetes, BUN >20 mg/dL, already on routine panels, flagged higher incident disability risk (exploratory analysis). Diabetes specificity was not reproduced in an independent cross-sectional population; confirmation in diabetic cohorts with hard-ADL endpoints is warranted.

## 1. Introduction

Blood urea nitrogen is measured in virtually every older adult who has ever had blood drawn. Beyond its classical role as a renal clearance marker, BUN integrates protein catabolism, hepatic ureagenesis, hydration status, and tubular reabsorption, and it rises predictably with age. Observational studies have repeatedly associated higher BUN — or the BUN-to-creatinine ratio — with adverse geriatric outcomes: machine-learning analyses of NHANES 2007–2018 ranked BUN as the second most important predictor of frailty in adults aged 60 and older (1), and in the China Health and Retirement Longitudinal Study (CHARLS), higher baseline BUN predicted falls over four years among community-dwelling adults with diabetes (2). A rapidly growing literature has instead bundled BUN with creatinine into ratio-based exposures — BUN/creatinine ratio and cognition with depression mediation (3), and a CHARLS preprint on incident sarcopenia (4).

Three gaps motivate the present study. First, the general-population BUN–disability association has never been stress-tested against the one confounder it cannot escape: age. Older kidneys run higher urea, and older bodies accumulate disability, so any crude gradient is suspect; yet published analyses typically adjust for age without reporting how much of the association the adjustment absorbs. Second, the literature is dominated by ratio-family exposures (BUN/Cr), which entangle the creatinine side — itself a function of muscle mass — with the urea signal; whether a *single-marker* BUN carries independent information has not been examined. Machine-learning prediction studies similarly treat BUN as one feature among many without interrogating the marker itself, and prediction performance is not exposure–outcome association evidence (5). Third, and most importantly, no study has asked whether the BUN–disability association *transports* across populations — whether the heterogeneity implied by clinically defined strata survives a different population, outcome, and design. Diabetes is the natural candidate for heterogeneity: osmotic diuresis and dehydration raise BUN, diabetic sarcopenia lowers creatinine, and the fall–BUN precedent in CHARLS adults with diabetes suggests the outcome relevance is not hypothetical.

We therefore designed a two-population decomposition study. In CHARLS (discovery), we followed adults aged 45 and older with baseline BUN for four waves of ADL difficulty, decomposing the crude association with a transparent adjustment ladder, cystatin C adjustment, and two estimands (prevalence and incidence). We tested six pre-specified effect modifiers by interaction, traced the surviving signal through four within-CHARLS consistency checks, and then audited whether the interaction structure transports to an independent cross-sectional population — with pre-specified tests of candidate explanations for any discrepancy, and the residual boundary reported as such. In NHANES 2007–2018 (an independent cross-sectional population), we re-examined the association with survey-weighted models in adults aged 60 and older, stratified by self-reported diabetes. We report the general-population null, the exploratory diabetes-stratified signal, and the boundary of its transportability with equal transparency, and we quantify — rather than lament — why Mendelian randomization cannot adjudicate causality for a diabetes-restricted effect.

## 2. Methods

### 2.1 Data sources and populations

#### CHARLS (discovery cohort) (6)

We used the 2015 blood-based subsample of CHARLS (N=13,068 individuals with stored BUN), linked to the ADL module at four subsequent waves (2015, 2018, 2020, and Wave 6 2020–2021; 37,564 person-waves). The analysis sample comprised complete cases on the exposure and the pre-registered covariate set (36,470 waves; 12,688 individuals; 9,011 events). Baseline age was reconstructed from the national ID document year of birth (available for 97.9% of the panel); implausible values below 40 years were set to missing (141 person-waves). Body mass index, smoking, and education were multiply imputed (m=5) and carried as imputed variables; the 2013 ADL measure (pre-exposure) served as a baseline covariate in a time-order-pure sensitivity subsample.

#### NHANES (independent cross-sectional population) (7)

We pooled six NHANES cycles (2007–2018) with serum BUN (LBXSBU), the physical functioning questionnaire (PFQ), and measured covariates, restricted to adults aged ≥60 (N=8,891 complete cases; 2,252 with self-reported diabetes, DIQ010). NHANES is an independent repeated cross-sectional survey; we therefore use it for directional consistency checking and boundary mapping in a cross-sectional design only, with mobile examination center weights divided by six.

### 2.2 Exposure and outcome

The exposure was baseline serum BUN (mg/dL), modeled continuously per SD (SD=4.69, panel-derived), as a clinical threshold (>20 mg/dL vs ≤20), and as the highest quartile (Q4, cut-point ≥17.93 mg/dL derived within the panel). The CHARLS outcome was any difficulty in six ADL items (dressing, bathing, eating, transferring, toileting, continence) at each wave post-exposure. The NHANES outcome was any reported functional difficulty across the 19 PFQ items.

### 2.3 Statistical analysis

#### Two estimands (pre-registered)

i. *Prevalence caliber*: mixed-effects logistic regression (random intercept by participant) for ADL difficulty at each post-exposure wave. (ii) *Incidence caliber*: Cox proportional-hazards models with age as the time scale, counting time from the 2015 examination to first ADL difficulty, with intervals defined by successive waves (2015→2018: 3 years; 2018→2020: 2; 2020→W6: 1), Efron ties, and right-censoring at the first wave with missing outcome. Proportional hazards were verified by global Schoenfeld tests (all p≥0.51).

#### Decomposition ladder

To quantify how much of the crude association each covariate block absorbs, we fitted: crude (sex + wave only), + age, + urban/rural and marital status, + BMI, smoking, and alcohol. We additionally refitted the main models with cystatin C (bl_cysc) added, and with the 2013 ADL baseline added in the time-order-pure subsample.

#### NHANES cross-sectional analysis and boundary mapping

Survey-weighted logistic regression (quasibinomial) with age, sex, race/ethnicity, education, poverty–income ratio, BMI, hypertension, and smoking; the same BUN parameterizations. The BUN×diabetes interaction in this population, and the outcome-narrowing audit below, serve as the cross-population consistency check and boundary mapping (Section 3.6).

#### Outcome-narrowing boundary audit (post hoc; disclosed)

To test whether the outcome-construct-width explanation could account for the pattern of the BUN×diabetes interaction in NHANES, we performed post hoc exploratory analyses in the same ≥60 complete-case sample (N=8,891) using survey-weighted logistic regression (‘svyglm’; PSUs nested in strata; weights WTMEC2YR/6), with the covariate set of the main NHANES analysis. Outcome width was varied on the same analytic sample: broad (code 5 counted as difficulty), strict (any difficulty), a severity binary (difficulty count ≥5), and the difficulty count itself (quasi-Poisson, with negative-binomial and log(valid PFQ items) offset sensitivities); BUN was expressed per SD, >20 mg/dL, and quartiles. The three pre-specified primary interaction tests (strict, broad, and count outcomes at per-SD exposure) form the Benjamini–Hochberg false-discovery-rate family; all other specifications are nominal sensitivities, all reported without selection (Supplement S7). These analyses were conceived in response to peer-review comments and are exploratory and hypothesis-generating (full post hoc statement in Supplement S7).

#### Interaction-guided discovery (exploratory; disclosed)

Because the adjusted general-population association was null, we tested six pre-specified, mechanistically motivated effect modifiers — age ≥60, sex, diabetes (HbA1c ≥6.5%), anemia (WHO sex-specific hemoglobin thresholds), CKD (CKD-EPI 2021 eGFR <60) (8), and BUN/creatinine ratio >15 — in the fully adjusted prevalence-caliber models; three of these modifiers (age ≥60, CKD, and diabetes) were pre-specified in the incidence caliber as well. Inference rests on interaction tests, not stratum-specific p-values; we report the full stratified table without selection. Across the 66 tests in this program (enumerated in supplement S6), the diabetes interaction survives a full Bonferroni threshold (p=3.1×10 < 0.05/66). All subgroup analyses are labeled exploratory; diabetes emerged as the only surviving modifier within CHARLS, and the cross-population consistency and boundary of this structure are audited and reported (Sections 3.6 and 4.3) rather than assumed.

#### Sensitivity analyses

Per the pre-registered hydration protocol: exclusion of participants hospitalized in the past year before blood draw (2015 inpatient care item), adjustment for fasting status at phlebotomy, and a seasonality layer (registered as non-executable: 99.5% of blood draws occurred in July–August). Additional: exclusion of BUN >40 mg/dL; diabetes defined strictly at HbA1c ≥7.0%; diabetes strata by age and sex; restricted cubic splines (3 knots at the 10th/50th/90th percentile) with likelihood-ratio testing; E-values for unmeasured confounding (hazard ratios converted to risk ratios per VanderWeele and Ding (9)).

#### Mendelian randomization

Two-sample MR with 203 independent BUN instruments (GCST90018948, N=344,052 (10)) against the frailty index (GCST90020053, N=175,226 (11)) was conducted and is reported in full (IVW, weighted median, MR-Egger, MR-PRESSO candidate, Steiger direction checks). We additionally compute the structural power implications of a diabetes-restricted effect given diabetes prevalence in the analytic sample.

#### Software

R 4.x (lme4, survival, survey); Python (pandas, statsmodels). Analysis code and result tables are archived with the submission. A multi-agent large language model–based assistant system (WorkBuddy) was used for analysis-code drafting, statistical pipeline execution, and manuscript formatting under author supervision; the authors take full responsibility for all content.

### 2.4 Ethics

This study is a secondary analysis of publicly available, fully de-identified data and involved no direct contact with human subjects. CHARLS was approved by the Biomedical Ethics Review Committee of Peking University (IRB00001052-11015), and all participants provided written informed consent. Each NHANES survey cycle was approved by the NCHS Ethics Review Board (formerly the NCHS Research Ethics Review Board), and all participants provided written informed consent. In accordance with applicable regulations for research involving only de-identified, publicly available data, the present study was exempt from additional institutional review board approval, and no additional informed consent was required.

## 3. Results

### 3.1 Cohort description

The CHARLS analysis sample (eTable 1) comprised 12,688 adults (mean age 60.1±10.1 years; 53.9% women; 51.2% aged ≥60) contributing 36,470 person-waves and 9,011 ADL-difficulty events. Diabetes prevalence (HbA1c ≥6.5%) was 13.0% (n=1,643); participants with diabetes were older, more often women, and had higher BMI (25.6 vs 23.7 kg/m²). Mean BUN was 15.4±4.7 mg/dL overall and similar in diabetes (15.6±5.2). ADL-difficulty prevalence declined across waves (28.8% in 2015 to 17.7% at Wave 6), reflecting survivor composition.

### 3.2 The crude association and its decomposition (Figure 1, Table 1)

In the prevalence caliber, higher BUN was strongly associated with ADL difficulty in crude models (per SD OR 1.143, 95% CI 1.095–1.194, p=1.5×10; >20 mg/dL OR 1.406; Q4 OR 1.273). Adding age *alone* reduced the per-SD estimate to 1.022 (p=0.33) — one covariate absorbed more than 95% of the crude association — and full adjustment left it unchanged (OR 1.020, p=0.37). Cystatin C adjustment drove the estimate precisely to unity (OR 1.006, 95% CI 0.971–1.043, p=0.73), indicating that the surviving crude signal is statistically absorbed by the cystatin-C–captured kidney-ageing dimension. In the incidence caliber there was no signal at any adjustment level, even crude (HR 0.976, p=0.32; fully adjusted HR 0.971, p=0.22; >20 mg/dL HR 1.00, p=0.999). A diagnostic decomposition of an earlier preliminary analysis — which had reported a positive incidence association (OR 1.07, p=0.005) using discrete-time hazard logits without age control — confirmed that adding age alone abolished it (OR 0.995, p=0.85), and that the choice of missing-wave handling was inconsequential (HR 0.976 vs 0.976 across censoring conventions). In CHARLS, the general-population BUN–disability association is an age-confounding artifact.

### 3.3 Interaction-guided discovery: diabetes is the only effect modifier (Figure 2)

Across the pre-specified interaction program (six modifiers in the prevalence caliber, three pre-specified in the incidence caliber), diabetes was the only modifier surviving multiple-testing correction (prevalence caliber: BUN×diabetes OR 1.186, 95% CI 1.059– 1.328, p=0.0031; incidence caliber: HR 1.234, 95% CI 1.101–1.384, p=3.1×10; BUN>20×diabetes HR 1.602, p=0.0064). Age, sex, anemia, and CKD interactions were null or inconsistent; the BUN/creatinine-ratio interaction was nominally significant only in the prevalence caliber (OR 0.882, p=0.030, direction opposite to the diabetes interaction) and did not survive correction (full table in supplement). Among the 66 tests performed in this program (enumerated in the supplement), the diabetes interaction is the only one surviving full Bonferroni correction.

### 3.4 Four consistency checks within CHARLS (Figure 3, Table 2)

Within CHARLS participants with diabetes (1,643 individuals; 1,485 events in the prevalence caliber; 266 first events in the incidence caliber), the signal was tested four ways, all within CHARLS:

1. *Prevalence caliber*: per SD OR 1.182 (95% CI 1.062–1.315, p=0.0023); BUN >20 mg/dL OR 1.653 (95% CI 1.210–2.259, p=0.0016); Q4 OR 1.427 (p=0.0081).
2. *Incidence caliber* (Cox, age as time scale — largely protected from reverse causation): per SD HR 1.168 (95% CI 1.052–1.296, p=0.0035); >20 mg/dL HR 1.462 (95% CI 1.067–2.003, p=0.018); the highest-quartile estimate was directionally positive but not significant (HR 1.224, p=0.15).
3. *Renal-marker adjustment, by caliber*: in the incidence caliber, adding cystatin C left the estimates essentially unchanged (HR 1.176, p=0.023; >20 mg/dL HR 1.403, p=0.043), and the >20 mg/dL association also survived in the prevalence caliber (OR 1.480, p=0.018). The per-SD prevalence-caliber estimate, however, was attenuated to null (OR 1.111, p=0.095). Independence from the cystatin-C axis therefore holds for the incidence caliber and the clinical threshold, not uniformly across parameterizations; in the general population, by contrast, cystatin C abolished the association in both calibers.
4. *Threshold robustness*: with diabetes defined strictly at HbA1c ≥7.0%, the incidence association persisted (HR 1.179, 95% CI 1.049–1.324, p=0.0057; 166 events); the prevalence caliber under this stricter definition was null (OR 1.108, p=0.15).

Within the diabetes stratum, the signal was directionally positive in every age and sex subgroup, strongest at ages 45–59 (HR 1.42, p=0.0098) and among women (HR 1.18, p=0.0035). Cross-population consistency of the association — and its lack of specificity there — is reported separately as a boundary audit (Section 3.6).

### 3.5 Dose–response shape and sensitivity analyses

Restricted cubic splines within diabetes confirmed non-linearity (likelihood-ratio p=0.0038) with a U-shaped dose–response: the minimum risk sat at the panel median (≈14.6 mg/dL), the upper arm rose steeply (OR 1.24 at 19.9 mg/dL; 1.66 at 24.1 mg/dL vs the median), and the lower arm rose modestly (OR 1.16 at the 5th percentile). The per-SD estimate is therefore dominated by the steep upper arm, which is exactly where the >20 mg/dL threshold operates. The diabetes-stratum signal was robust to exclusion of participants hospitalized in the year before blood draw (prevalence caliber OR 1.164, p=0.024; incidence HR 1.146, p=0.073 with 199 events; >20 mg/dL estimates directionally preserved with wider intervals: OR 1.443, p=0.055 and HR 1.385, p=0.090), adjustment for fasting status (HR 1.166, p=0.0042), and exclusion of BUN >40 mg/dL (HR 1.171, p=0.019). E-values were 1.47 (incidence caliber, HR→RR conversion) and 1.64 (prevalence caliber), with confidence-limit E-values of 1.23 and 1.32: an unmeasured confounder would need to associate with both BUN and disability by risk ratios of at least these magnitudes, independent of measured covariates, to explain away the finding. Seasonality adjustment was not executable (99.5% of draws in July–August) and is registered as such. The spline minimum coincided with the central knot (the panel median), so the precise location of the nadir should be interpreted with caution; splines were fitted in the prevalence caliber only.

### 3.6 Cross-population boundary audit in NHANES

The audit proceeded in three steps. First, the overall and diabetes-stratum associations. In NHANES adults aged ≥60, the fully adjusted BUN–functional-difficulty association was positive overall (per SD OR 1.241, 95% CI 1.147–1.343; >20 mg/dL OR 1.497). Within self-reported diabetes (n=2,252), the per-SD estimate was 1.190 (95% CI 1.011–1.400, p=0.040) and >20 mg/dL 1.489 (95% CI 1.064–2.082, p=0.023) — directionally consistent with the CHARLS diabetes stratum in both direction and approximate magnitude. Second, specificity. The association was also positive in participants without diabetes (OR 1.260, p=2.4×10), and the BUN×diabetes interactions were null (per SD OR 0.935, 95% CI 0.770–1.136, p=0.50; >20 mg/dL OR 1.022, p=0.91). The overall and stratified estimates come from different models — one fully adjusted model fit to the whole sample versus stratum-specific models — and are not a decomposition of a single model.

Third, we tested the outcome-construct-width explanation — the hypothesis that the broad NHANES functional-difficulty outcome masks a diabetes-specific interaction that would emerge under narrower outcomes — with three pre-specified post hoc interaction tests, Benjamini–Hochberg corrected: strict outcome OR 0.935 (q=0.574), broad outcome OR 0.943 (q=0.574), and severity-count RR 0.970 (q=0.379). Narrowing the outcome from broad to strict moved the interaction by 0.008 in the direction opposite to the hypothesis, with no gradient; a severity binary gave OR 0.918 (p=0.148), and the >20 mg/dL interactions were null in both outcome widths (OR 1.022, p=0.91; 1.057, p=0.79). Sensitivity analyses — age ≥45 window (OR 0.963 strict; 0.973 broad; N=10,761), eGFR and creatinine co-adjustment (0.937–0.972 across outcomes), negative binomial (θ=0.736; RR 0.971), an offset for the number of valid PFQ items (RR 0.972), and quartile interactions (Q2–Q4 vs Q1, OR 0.669–0.802) — were all directionally null (full table in Supplement S7).

No effect modification was detected; the outcome-construct-width explanation was tested and not supported; and the residual cross-population discrepancy remains an open, quantified boundary. Two single-factor explanations are excluded by CHARLS itself: reverse causation alone cannot produce the pattern, because CHARLS prevalence estimates in participants without diabetes were null (OR 0.988) despite the same exposure of established illness to a cross-sectional outcome; and the age window is not the driver, because restricting CHARLS to age ≥60 left the prevalence-caliber estimate null (OR 1.018, p=0.50; >20 mg/dL marginally positive, OR 1.162, p=0.032).

Discriminating among the remaining candidate explanations requires an independent cohort with HbA1c-confirmed diabetes and hard ADL endpoints (Section 4.3); item-level PFQ decomposition was not executable because the CDC distribution endpoint serves protected HTML in place of the XPT files.

### 3.7 Mendelian randomization: a structurally uninformative arm

Two-sample MR of genetically predicted BUN on the frailty index (203 instruments, IVW β=−0.0046, p=0.765; weighted median p=0.33; MR-Egger p=0.10; CI −0.035 to 0.026 frailty-index units) had only ∼6% power to detect the effect size compatible with the observational estimate (minimum detectable effect 0.043 units ≈ 0.58 SD of the frailty index). For a diabetes-restricted effect the situation is structurally worse: with diabetes prevalence of 12.9% in the full analytic panel (13.0% in the complete-case diabetes stratum of Section 3.1), population-based GWAS would dilute a diabetes-confined effect accordingly, reducing power to ≈0.1% (equivalent MDE ≈0.34 units ≈ 4.5 SD). Because diabetes-stratified GWAS with public summary statistics do not exist for either exposure or outcome, MR can provide no evidence for or against causality here — a quantitative, not rhetorical, limitation. The power-limited MR partition of Figure 3 visualises this precision boundary: its 95% CI lies wholly within the minimum detectable effect, which is why the null is reported as a power limit rather than evidence against causality.

## 4. Discussion

### 4.1 Principal findings

This study set out to test the popular observation that higher BUN accompanies disability in older adults and found something more instructive: a decomposition, a discovery, and a boundary. In the general population aged 45 and older in CHARLS, the crude association is real, large, and entirely spurious: age alone absorbs more than 95% of it, cystatin C erases what remains, and no incidence signal exists even before adjustment.

Within CHARLS diabetes, however, the same marker carries longitudinal information: higher BUN predicted incident ADL difficulty (HR 1.17 per SD), it was independent of the cystatin-C kidney-ageing axis in the incidence caliber, and it concentrated exactly where a clinician would look — above the 20 mg/dL line already printed on routine metabolic panels. And the audit maps where this signal ends: in an independent cross-sectional population the association was directionally consistent, but diabetes specificity was not reproduced, and the one explanation we could test for that discrepancy was not supported (Section 3.6).

### 4.2 Mechanistic interpretation

The cystatin-C contrast anchors the interpretation. In the general population, the BUN signal overlaps substantially with the kidney-ageing dimension captured by cystatin C — the crude association is statistically absorbed once that dimension is removed — and an observational design cannot separate the two. Within the diabetes stratum, the incidence-caliber association and the >20 mg/dL estimate survived cystatin C adjustment, which is evidence that the overlap is incomplete there. What the surviving signal is consistent with — stated as plausible mechanisms, not claims — includes pathways that do not run through GFR: BUN carries uremic-toxin and protein-catabolism information within the established classification of uremic solutes (12,13); osmotic diuresis and impaired urinary concentrating capacity in diabetes elevate BUN through water loss; diabetic sarcopenia depresses creatinine; protein catabolism raises ureagenesis; and uremia-associated muscle wasting is a recognized intervention target in dialysis populations (14). The U-shaped dose–response with a steep upper arm fits this reading: the upper arm tracks concentrating-mechanism failure and catabolic state, while the modest lower-arm elevation is compatible with malnutrition or hepatic synthesis contributions, although this lower-arm reading is speculative. The precedent of BUN predicting falls in CHARLS adults with diabetes (2) — attributed by its authors to fluid depletion — is consistent with the dehydration arm of the mechanism. We do not claim construct identity between BUN and cystatin C; both covary with age and overall health, and the decomposition establishes statistical overlap, not equivalence.

### 4.3 The cross-population discrepancy as an audited, open boundary

The independent cross-sectional population reproduced the direction of the diabetes-stratum association but not its specificity, and the discrepancy survives the explanations we could test. Our leading hypothesis — that the broad NHANES functional-difficulty outcome masks a diabetes-specific interaction — was tested with pre-specified post hoc outcome-narrowing analyses and was not supported: the interaction did not move toward the diabetes direction as the outcome narrowed, with no gradient across outcome widths (Section 3.6). Three directional hypotheses remain, and we state them as hypotheses, not findings. Reverse causation (established illness lowers creatinine and raises BUN while disability is already present) contributes to any cross-sectional pattern, but it cannot be the whole explanation, because CHARLS prevalence estimates in participants without diabetes were null despite the same design exposure. Diabetes ascertainment by self-report is misclassification-prone, and such misclassification tends to dilute the diabetes signal toward the null — the one directional consideration with methodological support that is consistent with both the absent interaction and the diabetes-stratum estimate not exceeding the non-diabetes estimate; we have no data to quantify it. Differences in population composition may also contribute. None of these candidates has been tested here; discriminating them requires an independent cohort with adjudicated (HbA1c-confirmed) diabetes and hard ADL endpoints, which defines the next step for this program. We therefore present the cross-sectional results as a boundary of transportability — quantified in Section 3.6 — rather than as confirmation or refutation of the diabetes-specific signal.

### 4.4 Clinical implication

In adults with diabetes, BUN >20 mg/dL — a value already reported on every routine panel, requiring no additional test, cost, or visit — flagged a group with ∼1.5-fold higher incidence of ADL difficulty over six years of follow-up in this exploratory analysis, whose diabetes specificity did not transport to the independent cross-sectional population (Section 4.3). This is not a proposal for a new biomarker; it is a proposal to read an existing one differently in a high-risk population. Given the demographic weight of diabetes in ageing societies, even modest risk stratification from a zero-cost marker merits external validation in diabetic cohorts with formal ADL endpoints.

### 4.5 Relation to prior work

Our results reframe rather than contradict the literature. Ratio-family studies (BUN/Cr for cognition (3), sarcopenia (4)) have implicitly assumed the urea signal generalizes; our decomposition shows that in the general population it does not, and that diabetes is where the single-marker signal lives. Machine-learning work ranking BUN among top frailty predictors in adults aged 60 and older (1) is consistent with our cross-sectional NHANES arm, and prediction frameworks in CHARLS that include BUN as a feature remain agnostic about the marker itself (5); analyses that bundle BUN within the creatinine-based eGFR construct examine a different exposure altogether (15). Methodologically, the study contributes a template: report the adjustment ladder, not only the adjusted model, and test heterogeneity by interaction rather than by fishing in strata.

## 5. Limitations

We frame this section as a completed audit: what we tested, what we found, and what it bounds. In the course of this study we tested two of our own candidate explanations — that BUN carries urea-toxin information beyond the cystatin-C–captured kidney-ageing dimension, and that the cross-population discrepancy reflects outcome construct width — and did not support either: the general-population association is statistically absorbed by the cystatin-C dimension (an overlap an observational design cannot disentangle), and the outcome-narrowing interaction tests in the independent cross-sectional population were all null.

1. The diabetes-stratum analyses are exploratory discoveries supported by within-CHARLS robustness (four consistency checks, Section 3.4) and directional cross-population consistency of the association, not pre-registered confirmatory tests; although the interaction survives full Bonferroni correction over 66 tests, targeted pre-registered confirmation is warranted.
2. *Specificity did not transport*: we tested the diabetes interaction in the independent cross-sectional population (p=0.50 and 0.91), the stratum-specific estimates (non-diabetes OR not lower than diabetes OR), and three pre-specified outcome-narrowing tests (all q≥0.379) — none supported diabetes specificity there. The specificity claim is therefore restricted to CHARLS, and we report the residual cross-population discrepancy as an open, quantified boundary (Section 3.6).
3. *The outcome-narrowing audit is post hoc*: it was conceived in response to peer-review comments and is exploratory and hypothesis-generating, with Benjamini–Hochberg correction over its three primary tests (Supplement S7). Interaction tests also have systematically lower power than main effects, so “no effect modification was detected” cannot be read as confirmation of absence.
4. *Diabetes ascertainment direction*: NHANES diabetes is self-reported, and self-report misclassification tends to dilute the diabetes signal toward the null — a directional consideration consistent with the absent interaction and with the diabetes-stratum estimate not exceeding the non-diabetes estimate; no data are available to quantify it.
5. Diabetes was defined by HbA1c (≥6.5%, ≥7.0%) in CHARLS and self-report in NHANES; neither captures disease duration, treatment, or glycemic trajectory, and residual confounding by diabetes severity is possible (E-values quantify but do not eliminate this).
6. CHARLS blood draws were almost entirely in July–August, so seasonality could not be tested; hydration could only be proxied by hospitalization exclusion and fasting status — no direct intake measures exist in CHARLS.
7. Deaths were treated as censoring (no competing-risk modeling); the 2020-wave hospitalization file was unavailable locally and registered as such.
8. Wave-6 ADL used a slightly different instrument; a time-order-pure subsample adjusting for the 2013 ADL baseline gave consistent, null-to-weaker general-population estimates.
9. The NHANES arm is cross-sectional by design and cannot speak to incidence.
10. MR could not adjudicate causality for the diabetes-specific effect — a structural limitation of available GWAS data, quantified in Section 3.7.
11. Effect sizes are moderate (HR 1.17 per SD); clinical utility depends on validation against disability endpoints in diabetic cohorts.

## 6. Conclusions

In CHARLS, the crude BUN–disability association in the general older population is an age-confounding artifact — a conclusion we demonstrate with a fully transparent decomposition rather than assert. Within diabetes in CHARLS, however, higher BUN predicted incident ADL difficulty in this exploratory analysis, robust to renal-marker adjustment in the incidence caliber, to hospitalization exclusion, and to threshold definitions, and directionally consistent in an independent cross-sectional population.

BUN >20 mg/dL on a routine panel is a zero-cost marker of elevated disability risk in this exploratory analysis and deserves targeted confirmation in diabetic cohorts with hard-ADL endpoints; the diabetes specificity of the signal itself did not transport to the independent population and is reported as an open, quantified boundary (Sections 3.6 and 4.3).

## Declarations

### Data availability

CHARLS and NHANES are publicly available de-identified surveys; source microdata are available from CHARLS and NHANES upon application; derived analysis panels are not redistributed. Analysis scripts, derived result tables and Supplement-generation code are available in the accompanying archive K1_analysis_code_v0.96.zip.

## Acknowledgments

The authors thank the CHARLS and NHANES teams and all survey participants.

## Author contributions (CRediT)

Xiaoyu Liang: conceptualization, methodology, formal analysis, data curation, software, writing—original draft. Liang Zhou: data curation, validation, visualization, writing—review & editing. Shanlin Hu (corresponding author): conceptualization, methodology, supervision, validation, writing—review & editing, project administration. All authors read and approved the final manuscript and meet ICMJE authorship criteria.

## Figure legends

**Figure 1.** Per-SD BUN and ADL disability: signal trajectory from the general population to the diabetes stratum. Squares are point estimates; horizontal lines are 95% CIs (log scale). Red = significant positive estimate (p<0.05); gray = not significant. Sections: prevalence caliber (CHARLS 45+), incidence caliber (Cox, age as time scale), diabetes stratum (HbA1c ≥6.5%), and NHANES boundary (independent cross-sectional population, adults aged ≥60). n = 12,688 CHARLS participants (prevalence), 4,842 (incidence risk set), 1,643 (diabetes); n = 8,891 NHANES adults aged ≥60 (2,252 with self-reported diabetes). BUN, blood urea nitrogen; ADL, activities of daily living; OR, odds ratio; HR, hazard ratio; CI, confidence interval; CysC, cystatin C.

*Alt text:* Forest plot of BUN–disability estimates in four sections; estimates shrink from 1.14 (crude, significant) to about 1.00 after age and cystatin C adjustment in the general population, then rise to 1.17–1.19 in the significant diabetes and NHANES rows; the diabetes prevalence estimate adjusted for cystatin C (1.11, p=0.095) is not significant and is shown in gray.

**Figure 2.** BUN–ADL interaction tests across pre-specified strata. (A) Prevalence-caliber interaction ORs (six pre-specified interactions); (B) incidence-caliber interaction HRs (three pre-specified interactions: diabetes, age ≥60, CKD). Squares are point estimates; horizontal lines are 95% CIs (log scale). Red = diabetes interaction; gray = other interactions. Diabetes was the only modifier significant in both calibers; only its incidence-caliber interaction survived Bonferroni correction for 66 tests (p=3.1×10 < 0.05/66 = 7.58×10), whereas the prevalence-caliber interaction (p=0.0031) did not. n=12,688 CHARLS participants. ADL, activities of daily living; BUN, blood urea nitrogen; OR, odds ratio; HR, hazard ratio; CI, confidence interval; CKD, chronic kidney disease.

*Alt text:* Two-panel forest plot of interaction terms; panel A shows six pre-specified interactions and panel B shows three (diabetes, age ≥60, CKD). Only the diabetes row is red with confidence intervals excluding 1 in both panels; diabetes is the only modifier significant in both calibers, but only its incidence-caliber interaction survives multiple-testing correction.

**Figure 3.** Diabetes-stratum signal in CHARLS, its cross-population boundary in NHANES, and the power-limited MR partition. Light-gray dividers separate the three zones. Upper zone (CHARLS diabetes stratum, n=1,643; 1,485 prevalence events; 266 first events; BUN per-SD effect estimates within the stratum): prevalence caliber OR 1.182 (p=0.0023); incidence caliber Cox HR 1.168 (p=0.0035); incidence caliber with cystatin C co-adjustment HR 1.176 (p=0.023); incidence caliber with diabetes defined at HbA1c ≥7.0% HR 1.179 (p=0.0057). Middle zone (NHANES boundary: independent cross-sectional population, adults aged ≥60, survey-weighted, N=8,891; BUN×diabetes interaction terms, Benjamini–Hochberg false-discovery-rate corrected): strict functional-difficulty outcome OR 0.935 (95% CI 0.770–1.136, p=0.500, q=0.574); severity-count RR 0.970 (95% CI 0.933–1.008, p=0.126, q=0.379). Lower zone (MR — power-limited: two-sample MR of genetically predicted BUN on the continuous frailty index; β in frailty-index units per SD BUN on an independent linear axis; main analysis IVW β −0.005, 95% CI −0.035 to 0.026, p=0.765, 274 SNPs; strict-QC IVW sensitivity β −0.005, 95% CI −0.040 to 0.031, p=0.800, 190 SNPs; dashed line marks the minimum detectable effect MDE = 0.0433 frailty-index units ≈ 0.58 SD of the frailty index, statistical power ≈ 6% for the observational-equivalent effect ≈ 0.005 frailty-index units; MDE and power from the archived MR power analysis, with frailty-index SD 0.075). The MR confidence intervals lie wholly within the MDE: the null reflects limited power, not evidence against causality. The three zones display different estimands — upper: within-stratum effect estimates (OR/HR); middle: survey-weighted interaction terms (OR/RR) testing effect modification; lower: MR β per SD BUN on a continuous outcome — and their magnitudes are not directly comparable. The upper two zones read as directional consistency and boundary mapping, not specificity replication; the lower zone is a quantitative power boundary. Squares are point estimates; horizontal lines are 95% CIs (log scale in the upper two zones, linear β scale in the lower zone). Red = significant positive estimate (p<0.05); gray = not significant (all middle-zone rows); light gray = power-limited MR estimates. BUN, blood urea nitrogen; OR, odds ratio; HR, hazard ratio; RR, risk ratio; CI, confidence interval; CysC, cystatin C; HbA1c, glycated hemoglobin; IVW, inverse-variance weighted; MDE, minimum detectable effect; SNP, single-nucleotide polymorphism.

*Alt text:* Forest plot in three zones separated by light-gray dividers. Upper zone (CHARLS diabetes stratum, n=1,643): four red rows with per-SD BUN effect estimates — prevalence-caliber OR 1.182, incidence-caliber Cox HR 1.168, Cox with cystatin C co-adjustment HR 1.176, and Cox with the HbA1c ≥7.0% definition HR 1.179 — all above 1 with confidence intervals excluding 1. Middle zone (NHANES boundary, N=8,891, survey-weighted, Benjamini–Hochberg corrected): two gray rows with BUN×diabetes interaction terms — strict outcome OR 0.935 [0.770, 1.136], q=0.574, and severity-count RR 0.970 [0.933, 1.008], q=0.379 — both null. Lower zone (MR — power-limited): two light-gray rows on a linear β axis — IVW β −0.005 [−0.035, 0.026] with 274 SNPs and strict-QC IVW β −0.005 [−0.040, 0.031] with 190 SNPs — both null, with a dashed line marking the minimum detectable effect (0.0433 frailty-index units, power ≈ 6%); the confidence intervals lie wholly within that line, so the null reflects limited power, not evidence against causality. The zones show different estimands (within-stratum effects, interaction terms, and MR β on a continuous outcome) whose magnitudes are not directly comparable; the upper two zones read as directional consistency and boundary mapping, not specificity replication.

**Tables (to be typeset from archived CSVs; editable Word tables, one per page, after References)**

**Table 1.** Adjustment ladder, general population (per SD, >20, Q4 × crude/+age/+urban+married/+full × two calibers). *(Source: k1_a_arm_ladder_results.csv. Renumbered from former Table 2.)*

**Table 2.** Diabetes stratum: within-CHARLS consistency checks with sensitivity analyses (hospitalization exclusion, fasting adjustment, BUN>40 exclusion, age/sex strata, E-values). *(Source: k1_a_arm_dm_stratum_results.csv + k1_sens_dm_results.csv. Renumbered from former Table 3; title updated from “five consistency checks” in the L3 revision.)*

*(Former Table 1 — baseline characteristics by diabetes status — moved to the Supplement as eTable 1 to meet the JGMS five-element limit: 3 figures + 2 tables.)*

**Supplement (single PDF, continuous pagination; elements numbered eTable 1 and S1–S7)**

**eTable 1.** Baseline characteristics, CHARLS analysis sample (overall / diabetes / non-diabetes): age, female %, urban %, married %, BMI, smoking, alcohol, BUN mean±SD, BUN>20 %, diabetes %. *(Moved from main text to meet the five-element limit. Values verified: overall n=12,688, age 60.1±10.1, 53.9% female, urban 25.7%, married 83.7%, BMI 23.9, smoke 18.7%, drink 34.8%, BUN 15.4±4.7, >20 14.3%, DM 13.0%; DM n=1,643: age 62.3±9.5, 57.4% female, urban 33.0%, BMI 25.6, BUN 15.6±5.2, >20 15.0%.)*

S1. Full stratified table. S2. Deviation and exploratory-analysis disclosure (pre-registration Appendix A1, translated). S3. MR full results and dilution derivation. S4. Missing-wave convention diagnostic. S5. Preliminary-analysis decomposition (age absorption in discrete-time hazard logits). **S6. Enumerated list of the 66 tests underlying the Bonferroni denominator** — **48 prevalence-caliber strata (16 subgroups** × **3 exposure parameterizations), 6 prevalence-caliber interactions, and 12 incidence-caliber strata** — **plus 4 supplementary interaction tests disclosed for completeness. Every estimate transcribed from ‘k1_a_arm_subgroup_results.csv’** and ‘k1_a_arm_dm_stratum_results.csv’; full list in the archived ‘K1_S6_ 枚 清 _2026-12-05.md’.

**S7. Outcome-narrowing boundary audit (L2): complete results.** All 30 rows below were transcribed mechanically from the archived ‘K1_L2_results.csv’ (three-decimal rounding; values with absolute magnitude below 0.001 rendered in scientific notation; zero manual entry; row-by-row read-back verification against the CSV). Models are survey-weighted (‘svyglm’; PSUs nested in strata; weights WTMEC2YR/6): binary outcomes quasibinomial, counts quasipoisson, with negative-binomial (θ estimated by unweighted ‘glm.nb’) and ‘log(valid PFQ items)’ offset sensitivities for counts. The three pre-specified primary interaction tests (strict, broad, and count outcomes at per-SD exposure) form the Benjamini–Hochberg false-discovery-rate family (q column); every other row is a nominal sensitivity, all reported without selection. Outcome labels: *strict* = any difficulty (PFQ code 2/3/4 ≥1); *broad* = code 5 counted as difficulty; *severe* = difficulty count ≥5; *count* = difficulty count; *count_broad* = broad difficulty count; *Q4* rows = highest BUN quartile vs Q1 interaction. Samples: *main* = full ≥60 complete-case sample (N=8,891); *joint* = common sample with both strict and broad outcomes non-missing (N=8,891); *dm1/dm0* = self-reported diabetes / no diabetes strata; *ge45* = age ≥45 window (actual incremental N=10,761, an independent sensitivity with real incremental sample, not equivalent to the ≥60 core); *renal* = eGFR/creatinine co-adjustment from the dedicated renal file (cystatin C unavailable in NHANES). Term ‘bun_z:dm’ /

‘bun_gt20:dm’ = BUN×diabetes interaction; ‘bun_z’ / ‘bun_gt20’ = BUN main effect (non-diabetes reference group in interaction models).

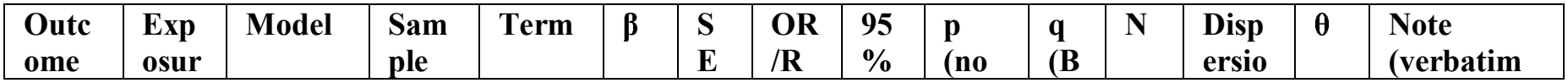
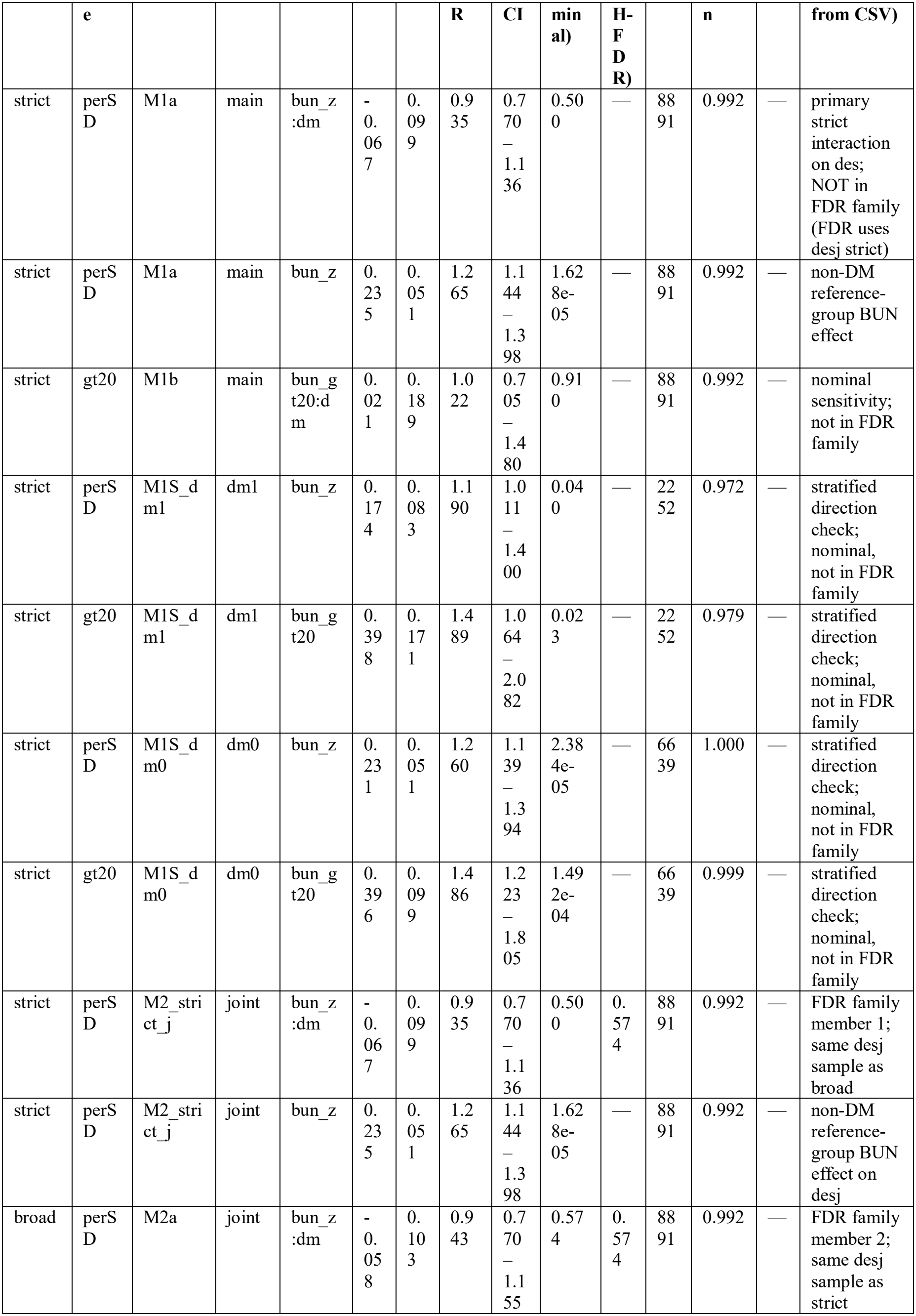
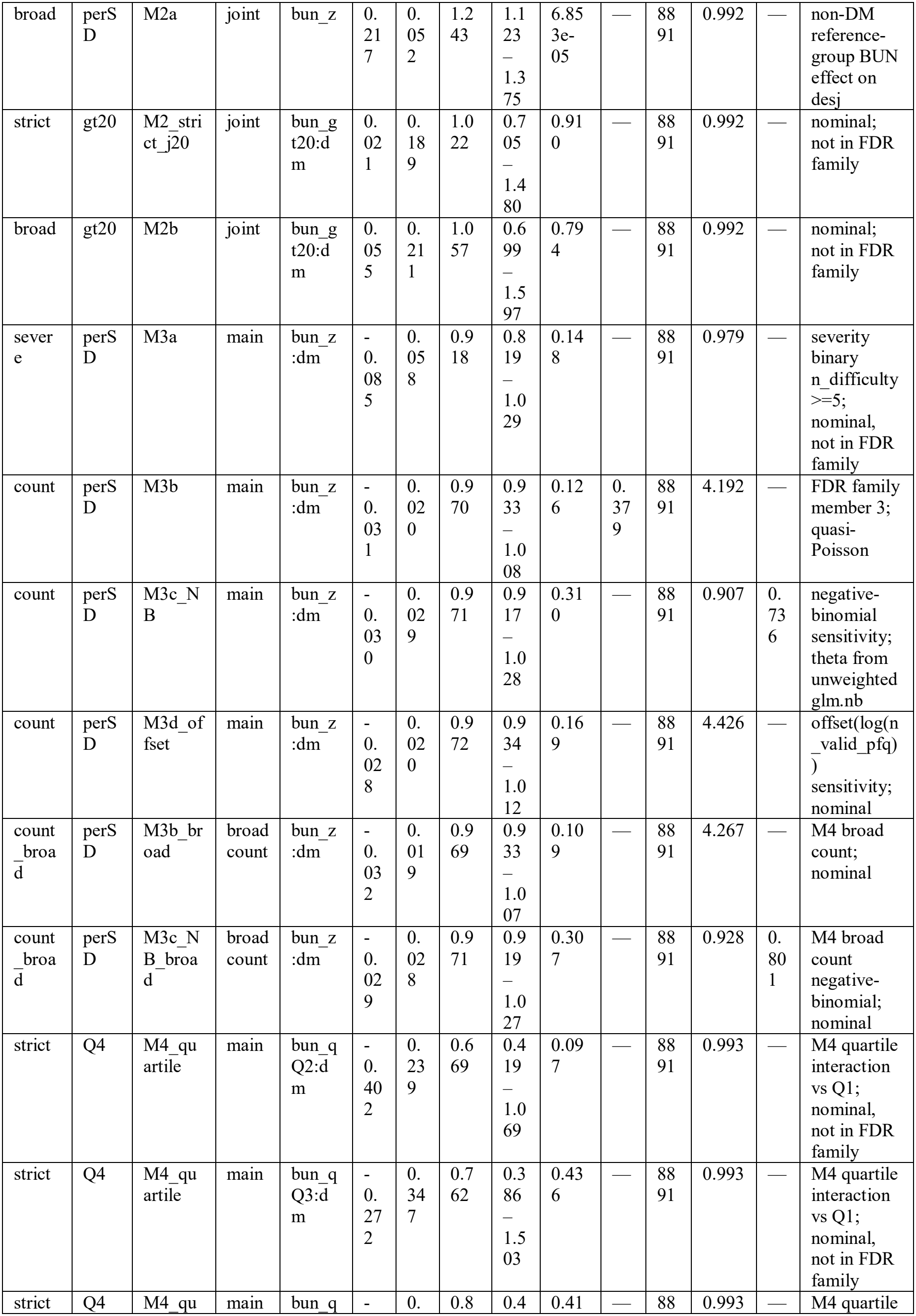
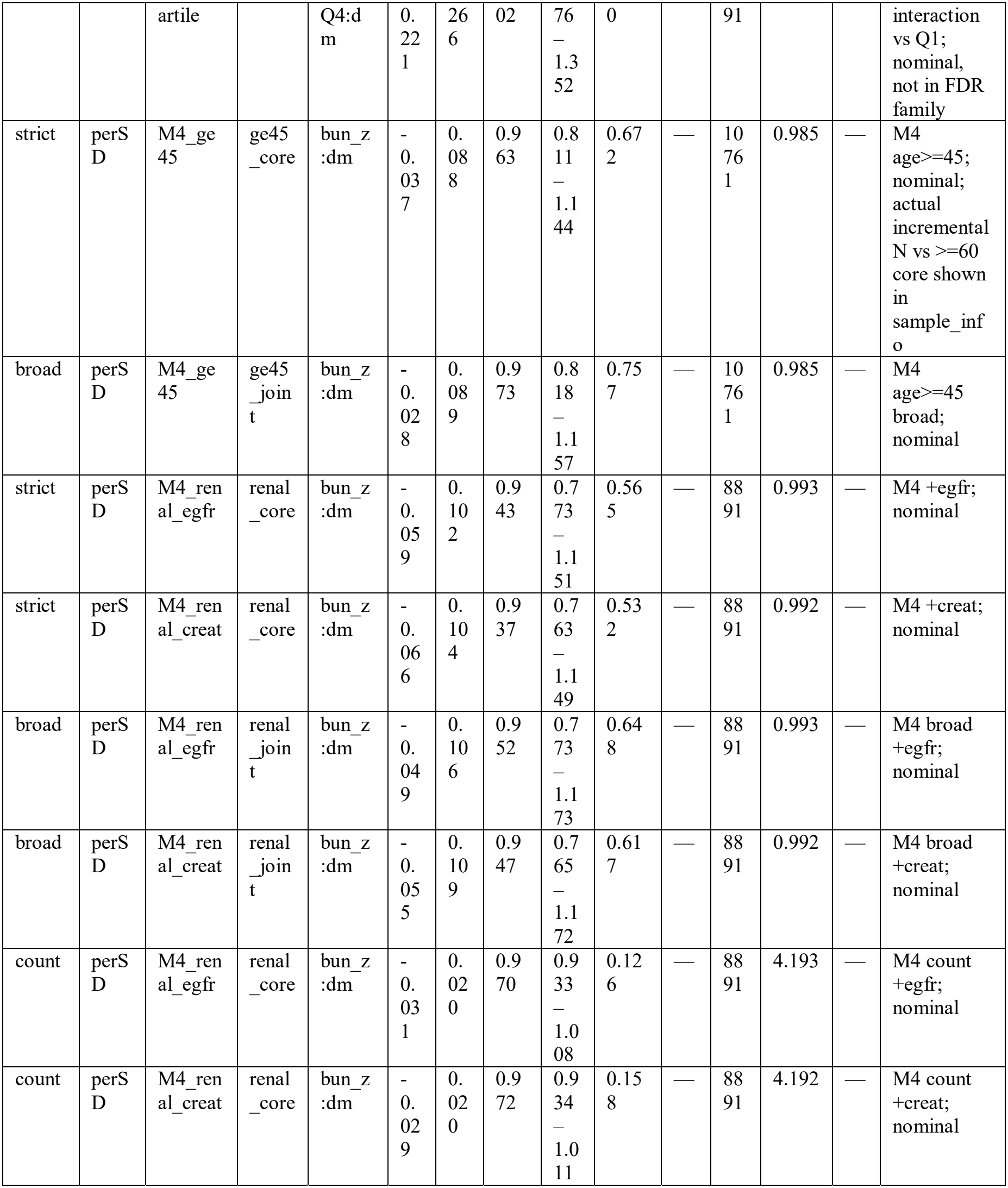

| **Outcome** | **Exposure** | **Model** | **Sample** | **Term** | **β** | **SE** | **OR/RR** | **95% CI** | **p (nominal)** | **q (BH-FDR)** | **N** | **Dispersion** | **θ** | **Note (verbatim from CSV)** |
|---|---|---|---|---|---|---|---|---|---|---|---|---|---|---|
| strict | perSD | M1a | main | bun_z:dm | -0.067 | 0.099 | 0.935 | 0.770–1.136 | 0.500 | — | 8891 | 0.992 | — | primary strict interaction on des; NOT in FDR family (FDR uses desj strict) |
| strict | perSD | M1a | main | bun_z | 0.235 | 0.051 | 1.265 | 1.144–1.398 | 1.628e-05 | — | 8891 | 0.992 | — | non-DM reference-group BUN effect |
| strict | gt20 | M1b | main | bun_gt20:dm | 0.021 | 0.189 | 1.022 | 0.705–1.480 | 0.910 | — | 8891 | 0.992 | — | nominal sensitivity; not in FDR family |
| strict | perSD | M1S_dm1 | dm1 | bun_z | 0.174 | 0.083 | 1.190 | 1.011–1.400 | 0.040 | — | 2252 | 0.972 | — | stratified direction check; nominal, not in FDR family |
| strict | gt20 | M1S_dm1 | dm1 | bun_gt20 | 0.398 | 0.171 | 1.489 | 1.064–2.082 | 0.023 | — | 2252 | 0.979 | — | stratified direction check; nominal, not in FDR family |
| strict | perSD | M1S_dm0 | dm0 | bun_z | 0.231 | 0.051 | 1.260 | 1.139–1.394 | 2.384e-05 | — | 6639 | 1.000 | — | stratified direction check; nominal, not in FDR family |
| strict | gt20 | M1S_dm0 | dm0 | bun_gt20 | 0.396 | 0.099 | 1.486 | 1.223–1.805 | 1.492e-04 | — | 6639 | 0.999 | — | stratified direction check; nominal, not in FDR family |
| strict | perSD | M2_strict_j | joint | bun_z:dm | -0.067 | 0.099 | 0.935 | 0.770–1.136 | 0.500 | 0.574 | 8891 | 0.992 | — | FDR family member 1; same desj sample as broad |
| strict | perSD | M2_strict_j | joint | bun_z | 0.235 | 0.051 | 1.265 | 1.144–1.398 | 1.628e-05 | — | 8891 | 0.992 | — | non-DM reference-group BUN effect on desj |
| broad | perSD | M2a | joint | bun_z:dm | -0.058 | 0.103 | 0.943 | 0.770–1.155 | 0.574 | 0.574 | 8891 | 0.992 | — | FDR family member 2; same desj sample as strict |
| broad | perSD | M2a | joint | bun_z | 0.217 | 0.052 | 1.243 | 1.123–1.375 | 6.853e-05 | — | 8891 | 0.992 | — | non-DM reference-group BUN effect on desj |
| strict | gt20 | M2_strict_j20 | joint | bun_gt20:dm | 0.021 | 0.189 | 1.022 | 0.705–1.480 | 0.910 | — | 8891 | 0.992 | — | nominal; not in FDR family |
| broad | gt20 | M2b | joint | bun_gt20:dm | 0.055 | 0.211 | 1.057 | 0.699–1.597 | 0.794 | — | 8891 | 0.992 | — | nominal; not in FDR family |
| severe | perSD | M3a | main | bun_z:dm | -0.085 | 0.058 | 0.918 | 0.819–1.029 | 0.148 | — | 8891 | 0.979 | — | severity binary n_difficulty>=5; nominal, not in FDR family |
| count | perSD | M3b | main | bun_z:dm | -0.031 | 0.020 | 0.970 | 0.933–1.008 | 0.126 | 0.379 | 8891 | 4.192 | — | FDR family member 3; quasi-Poisson |
| count | perSD | M3c_NB | main | bun_z:dm | -0.030 | 0.029 | 0.971 | 0.917–1.028 | 0.310 | — | 8891 | 0.907 | 0.736 | negative-binomial sensitivity; theta from unweighted glm.nb |
| count | perSD | M3d_offset | main | bun_z:dm | -0.028 | 0.020 | 0.972 | 0.934–1.012 | 0.169 | — | 8891 | 4.426 | — | offset(log(n_valid_pfq)) sensitivity; nominal |
| count_broad | perSD | M3b_broad | broad count | bun_z:dm | -0.032 | 0.019 | 0.969 | 0.933–1.007 | 0.109 | — | 8891 | 4.267 | — | M4 broad count; nominal |
| count_broad | perSD | M3c_NB_broad | broad count | bun_z:dm | -0.029 | 0.028 | 0.971 | 0.919–1.027 | 0.307 | — | 8891 | 0.928 | 0.801 | M4 broad count negative-binomial; nominal |
| strict | Q4 | M4_quartile | main | bun_qQ2:dm | -0.402 | 0.239 | 0.669 | 0.419–1.069 | 0.097 | — | 8891 | 0.993 | — | M4 quartile interaction vs Q1; nominal, not in FDR family |
| strict | Q4 | M4_quartile | main | bun_qQ3:dm | -0.272 | 0.347 | 0.762 | 0.386–1.503 | 0.436 | — | 8891 | 0.993 | — | M4 quartile interaction vs Q1; nominal, not in FDR family |
| strict | Q4 | M4_quartile | main | bun_qQ4:dm | -0.221 | 0.266 | 0.802 | 0.476–1.352 | 0.410 | — | 8891 | 0.993 | — | M4 quartile interaction vs Q1; nominal, not in FDR family |
| strict | perSD | M4_ge45 | ge45_core | bun_z:dm | -0.037 | 0.088 | 0.963 | 0.811–1.144 | 0.672 | — | 10761 | 0.985 | — | M4 age>=45; nominal; actual incremental N vs >=60 core shown in sample_info |
| broad | perSD | M4_ge45 | ge45_joint | bun_z:dm | -0.028 | 0.089 | 0.973 | 0.818–1.157 | 0.757 | — | 10761 | 0.985 | — | M4 age>=45 broad; nominal |
| strict | perSD | M4_renal_egfr | renal_core | bun_z:dm | -0.059 | 0.102 | 0.943 | 0.773–1.151 | 0.565 | — | 8891 | 0.993 | — | M4 +egfr; nominal |
| strict | perSD | M4_renal_creat | renal_core | bun_z:dm | -0.066 | 0.104 | 0.937 | 0.763–1.149 | 0.532 | — | 8891 | 0.992 | — | M4 +creat; nominal |
| broad | perSD | M4_renal_egfr | renal_joint | bun_z:dm | -0.049 | 0.106 | 0.952 | 0.773–1.173 | 0.648 | — | 8891 | 0.993 | — | M4 broad +egfr; nominal |
| broad | perSD | M4_renal_creat | renal_joint | bun_z:dm | -0.055 | 0.109 | 0.947 | 0.765–1.172 | 0.617 | — | 8891 | 0.992 | — | M4 broad +creat; nominal |
| count | perSD | M4_renal_egfr | renal_core | bun_z:dm | -0.031 | 0.020 | 0.970 | 0.933–1.008 | 0.126 | — | 8891 | 4.193 | — | M4 count +egfr; nominal |
| count | perSD | M4_renal_creat | renal_core | bun_z:dm | -0.029 | 0.020 | 0.972 | 0.934–1.011 | 0.158 | — | 8891 | 4.192 | — | M4 count +creat; nominal |

**Post hoc analyses statement (S7, verbatim).** The analyses reported here were not specified a priori. They were conceived in response to peer-review comments noting that the diabetes-specific interaction observed in the CHARLS arm was not reproduced in the NHANES cross-sectional population (interaction p = 0.50 and 0.91 for per-SD and >20 mg/dL BUN, respectively). Accordingly, the outcome-narrowing and severity-proxy analyses (strict versus broad functional-difficulty definitions and difficulty counts), the alternative BUN specifications, and the renal co-adjustment models are exploratory and hypothesis-generating. Multiple exploratory interaction tests were corrected with the Benjamini–Hochberg false-discovery-rate procedure, and nominal p values are reported alongside adjusted q values for transparency. These results should be interpreted as checks of the “outcome-construct-width” explanation for the cross-arm discrepancy rather than as confirmatory evidence of diabetes-specific effect modification; independent replication in a cohort with adjudicated diabetes and hard-ADL endpoints is required before any causal or mechanistic claim is made.

